# Perceived self-efficacy, attitudes, and social approval for oral pre-exposure prophylaxis for HIV and exposure to demand creation messaging in two Kenyan counties: a cross-sectional comparative study involving adolescent girls and young women

**DOI:** 10.64898/2026.12.26.26371510

**Authors:** Abednego M. Musau, Daniel K. Were, Regien Biesma, Albert K. Tele, Susan Ontiri, Jelle Stekelenburg

## Abstract

**Introduction:** The high HIV incidence among adolescent girls and young women (AGYW) in sub-Saharan Africa warrants the optimal scale-up of pre-exposure prophylaxis (PrEP). Yet, PrEP uptake is suboptimal due to low demand. Interventions creating PrEP demand may yield increased PrEP self-efficacy, modified attitudes and perceived approval from AGYW’s influencers, but evidence is limited. We evaluated AGYW oral PrEP self-efficacy, attitudes and, perceived influencers’ approval alongside exposure to AGYW-centered PrEP messages in Kenya.

**Methods:** We conducted a comparative cross-sectional survey involving 693 AGYW from 24 community health units in Migori and Homa Bay Counties. In both counties, PrEP messaging was generalised to all populations, but AGYW-centered messaging was implemented in Migori. Trained female enumerators mapped households where AGYW resided within the 24 community health units, recruited and consented eligible AGYW, and collected data using interviewer-administered questionnaires. We fitted generalized linear models for mean scores on PrEP self-efficacy, positive attitudes, and perceived influencers’ approval, controlling for socio-economic covariates, and by county and exposure to PrEP messages.

**Results:** Between September 2020 and February 2021, 693 AGYW (Homa Bay −344; Migori-349) were surveyed. Participants’ mean age was 19.8 (SD=2.5); 56% were never married, 46% were nulliparous, and 56% were from the two poorest wealth quintiles. Mean item scores for PrEP self-efficacy, positive attitudes, and perceived approval ranged between 3.03 and 4.04 (max 5). Participants from Migori scored significantly higher on PrEP attitudes (β=0.150, 95% CI [0.039 - 0.260], *p=.008* but not for self-efficacy (β=0.025, 95% CI [-0.086 - 0.136], *p=.658)* or perceived approval (β=0.065, 95% CI [-0.072 - 0.201], *p=.352.* Exposure to AGYW-centered messages was significantly higher in Migori (47% vs 16%, *p <.001*). Across the counties, participants exposed to AGYW-centered messaging scored significantly higher for PrEP self-efficacy (β=0.186, 95% CI [0.061 – 0.310], *p=.004* and positive attitudes (β=0.137, 95% CI [0.015 - 0.259], *p=.027* but not for perceived approval (β=0.021, 95% CI [-0.134 - 0.176], *p=.792*.

**Conclusions:** AGYW-centered messaging may have contributed to higher scores on PrEP attitudes at the population level in the two Kenyan counties and yielded higher scores on PrEP self-efficacy and attitudes among exposed AGYW. The findings suggest that designing demand creation PrEP messages targeted at AGYW may accelerate shifts in crucial intermediate outcomes along the uptake pathway, but rigorous evaluations are warranted.

## Introduction

Sub-Saharan Africa (SSA) contributed 50% of the estimated 1.3 million new HIV infections in 2024 [1]. Among these new infections, two in three occurred among women, illustrating how gendered structural, social, economic, and biological factors coalesce to increase their vulnerability. Although vulnerability among women is universal, adolescent girls and young women (AGYW) - especially in SSA - bear inordinate risks for HIV acquisition. Contributing 171,000 new infections in 2024, AGYW in the region accounted for over a quarter of new infections across all age groups [1]. The unique vulnerabilities AGYW face demand the rapid introduction and scale-up of promising HIV prevention and treatment interventions and the design of innovative approaches to support their holistic implementation [2], [3].

Pre-exposure prophylaxis (PrEP) for HIV prevention was recommended a decade ago, and progressive scale-up efforts are ongoing in SSA [4]. PrEP is available in three highly efficacious formulations: oral, injectable [5], [6] and vaginal ring [5]. PrEP is advantageous for circumventing the power dynamics experienced by AGYW that hinder decision-making and adherence to most combination prevention interventions, but its optimal uptake and adherence are essential for effective prevention [4]. Recent studies document suboptimal demand for, uptake of, and adherence to PrEP among AGYW due to multiple individual, structural, social, and health system barriers [6], [7], [8], [9], [10]. To address these barriers holistically and to optimize PrEP uptake and persistence, multiple community engagement, demand creation, and service delivery approaches are being investigated through implementation research [11].

The innovation adoption model has been employed by players in marketing and communication to influence the design of advertising strategies [12]. Adapting this model for PrEP, candidates would navigate five steps - awareness, interest, evaluation, trial, and adoption (AIETA) - to initiate and sustain PrEP use. Progression through these steps may appear to be linear, but decision-making processes are complex and influenced by multiple determinants at the individual, interpersonal, structural, and ecological levels [13]. AGYW-centered interventions for generating demand for PrEP would work towards accelerating progression of eligible AGYW through the steps in the innovation adoption model. Consequently, the model provides a plausible framework for evaluating the progress achieved by demand generation interventions for PrEP. For instance, awareness could be investigated by assessing AGYW’s level of comprehension about PrEP, interest could be evaluated by assessing AGYW’s attitudes towards PrEP and intention to use; evaluation and trial could be measured by investigating the AGYW’s self-efficacy to access and use PrEP. Adoption could be assessed by the number of AGYW who initiate or maintain PrEP use when in need. The Eita! model, trialed in South Africa, illustrates a case study on the adaptation of the innovation adoption model to inform the design and evaluation of a PrEP demand creation strategy [14]. Since PrEP is still the newest intervention in the combination prevention package, additional case studies on the utility of innovative approaches for demand creation are needed.

Providing AGYW with information to increase their knowledge about PrEP without addressing individual and community drivers that influence their intention, willingness and competencies towards PrEP is inadequate to stimulate uptake and sustainable use [15]. Approaches for creating demand for PrEP among AGYW should be innovative and multi-pronged to surmount their ambivalence about using preventive interventions, low risk perception and the perceived stigma towards PrEP while creating an amiable social environment that endorses and supports AGYW to use it [16]. Human-centered design (HCD), which involves the co-creation of insight-driven solutions with end-users, is a promising approach for developing audience-tailored prevention interventions [17]. There are promising results on the use of HCD in the HIV sector, such as increasing HIV testing and treatment [18] and engaging young people with HIV services [19], [20]. Evidence is needed to demonstrate how interventions grounded in HCD principles contribute to creating sustainable demand for PrEP among AGYW in HIV-prone contexts.

Kenya, one of SSA’s high HIV burden nations, started PrEP implementation in 2017 guided by a multi-component PrEP Implementation Framework [21]. The framework identified awareness and demand creation as prerequisites for PrEP service delivery, creating opportunities for implementation programs to explore the use of innovative audience-specific approaches. Kenya’s national scale-up was led by the government and supported by several donor-funded projects such as Jilinde [22], Partners Scale-Up [23] and Prevention Options for Women Evaluation Research [24]. Jilinde, whose interventions are described in this article, employed HCD-informed approaches to create demand for PrEP targeting AGYW, key populations, and HIV-negative individuals in sero-discordant relationships [22].

### Jilinde’s AGYW-centered demand creation interventions

The interventions were co-created through an inclusive process involving HCD experts, AGYW, Ministry of Health stakeholders, and representatives from civil society organizations from Migori County - the county specifically supported for scaling PrEP among AGYW by the Jilinde project. The design process followed three IDEO.ORG’s critical steps: inspiration, ideation, and implementation [25]. During the inspiration phase, qualitative research generated insights that grounded the intervention design. The ideation and implementation phases constituted multiple rounds of prototyping. The final interventions positioned PrEP as a tool inspiring AGYW to take charge and plan their lives. The intervention comprised *peer-led conversations*, *brighter future events*, and information and educational materials (IECs) targeting AGYW, while road shows and theatre activations targeted the general public. Interventions were collectively implemented through a campaign titled *KujiPrEP ni kujipanga poa,* which is Swahili for ‘*Using PrEP is planning yourself well.*’ The intervention components and the expected outcomes are summarized in Table 1.

**Table 1:** Jilinde’s AGYW-centered demand creation interventions for PrEP.

| **Component** | **Brief description of what component entailed** | **Target audience** | **Expected outcomes** |
|---|---|---|---|
| Peer-led Conversations and Referrals | Face-to-face PrEP group sessions lasting 60 minutes led by satisfied AGYW PrEP users who mobilize their peers through peer networks and make referrals for PrEP services | AGYW | Increase awareness and knowledge, shift perceptions towards PrEP, and create demand |
| Brighter Future Events | Events involving 15-20 AGYW that include edutainment, financial literacy, skill building, PrEP and family planning messages, and services/referral | AGYW |  |
| AGYW IEC materials branded “*KujiPrEP ni kujipanga poa*” | Brochures, T-shirts, posters, fliers, hoodies, vests, reflector jacket, carrier bag, notebook, phone sticker, wristbands and pencil pouches | AGYW | Increase visibility and awareness of PrEP while eliciting interest in more information among eligible individuals |
| Road shows | A branded truck travelling around targeted community venues and markets disseminating PrEP information and distributing IEC materials | General population | Increase awareness of PrEP and elicit support for its use by eligible individuals |
| Community theatre activations | Community drama sessions conducted in marketplaces | General population |  |

Parallel to the implementation of the AGYW-centered demand creation messages in Migori County, the Ministry of Health in Kenya adopted a national campaign branded *JipendeJiPrEP,* which in Swahili means ‘*love yourself, PrEP yourself’*. This campaign entailed the dissemination of PrEP information through television, radio, social media platforms (Facebook, Twitter and WhatsApp) and community engagement through promotional events [26]. The campaign aimed at creating general awareness and normalizing conversations about PrEP in communities, creating an enabling environment for PrEP uptake. In this article, we present findings from a study aiming to (1) compare scores on PrEP self-efficacy, attitudes, and perceived social approval for PrEP between AGYW from communities where AGYW-centered messaging was implemented and AGYW from communities where messages for the national campaign were implemented, (2) determine AGYW’s exposure to the AGYW-centered messaging and the factors associated with exposure, and (3) compare scores on PrEP self-efficacy, attitudes, and perceived social approval between AGYW exposed to the AGYW-centered messages and those who were not.

## Methods

### Ethics statement

Ethical approval was obtained from the Kenya Medical Research Institute Scientific and Ethics Review Unit (#KEMRI/RES/7/3/1); permission to conduct the study was sought from the respective Departments of Health of the Migori and Homa Bay County Governments, and a research permit (# 938547) was obtained from the National Commission for Science, Technology and Innovation. Before participation, all participants were informed of the study objectives, procedures, and voluntary nature of participation, after which they provided written informed consent. The ethics review board granted a waiver of parental or guardian consent for adolescent girls aged 15–17 years, as the study included only married or parous adolescents, who are considered emancipated minors. The informed consent procedures for these adolescents were identical to those applied to participants aged 18–19 years and adhered to the 2015 *Guidelines for Conducting Adolescents’ Sexual and Reproductive Health Research in Kenya*.

### Study design

This study used a comparative cross-sectional design, surveying AGYW living in households from selected community health units (CHUs) in Migori and Homa Bay Counties. This design (a post-test-only approach) was adopted to capture a snapshot of the influence of the AGYW-centered messages on the three measures, as it was not feasible to collect pre-intervention data [27], [28], [29]. The pressure to implement the interventions immediately after the design process precluded collecting pre-intervention data.

### Study setting

The study was conducted in 24 CHUs in Migori and Homa Bay Counties – 12 CHUs each. Migori and Homa Bay Counties are located in South-Western Kenya. Migori and Homa Bay are among Kenya’s top five counties in HIV prevalence and incidence [30]. In Migori County, the AGYW-centered interventions were implemented in communities surrounding 12 health facilities of varying levels spread across eight sub-counties. These facilities were the County referral hospital, four Sub-county hospitals, three private facilities, and four health centres. In Homa Bay County, 12 health facilities matching those in Migori County by level were selected from seven sub-counties based on Kenya’s Essential Package for Health stratification. A CHU was randomly selected to serve as the primary sampling unit in each facility. A typical CHU serves 100 households and is covered by 10 community health promoters (CHPs) supervised by a Community Health Assistant based on Kenya’s Community Health Strategy [31].

### Sample size and sampling procedures

We used the formula for comparing proportions between two independent populations to estimate the sample size. The study was powered to detect a 10% difference in the proportion of AGYW in the two counties reporting comprehensive knowledge of PrEP based on a composite generated from a dichotomous (binary) scale consisting of ten statements, each with ‘yes’ and ‘no’ response options. In the absence of studies on knowledge about PrEP, we employed estimates on comprehensive knowledge for HIV transmission and prevention among AGYW based on the 2018 Kenya Population-based HIV Impact Assessment (KENPHIA) [32]. In the KENPHIA, on average 39.7% of AGYW from Kenya responded correctly to the five questions on HIV transmission and prevention. Using the KENPHIA estimate, we hypothesized that the proportion of AGYW with comprehensive knowledge of PrEP in Homa Bay County would be around the national average of 39.7%, while the proportion in Migori County would be 10 percentage points higher. Using these assumptions, we calculated the sample size for the county comparison of comprehensive PrEP knowledge, assuming a two-sided 95% confidence level, 80% power, and a 1:1 ratio between groups. We needed a sample of 387 AGYW per county to detect the hypothesized 10-percentage-point difference. To reach this, 33 AGYW were allocated to each of the 12 CHUs per county. The three outcomes reported in this article were not separately powered.

### Participant recruitment procedures

Trained CHPs from the 24 CHUs conducted mapping and listing of all the households within their respective units where AGYW lived without capturing the AGYW’s details. The lists generated were employed for recruitment of eligible AGYW by trained female enumerators accompanied by CHPs. Starting from an estimated central location of each CHU, the paired female enumerator and CHP used the ‘spin-a-pen method’ to randomly identify the direction where they would start data collection. Using the direction pointed to by the tip of the pen, the pair visited the first household on the list and subsequently moved to other listed households in the same direction, conducting eligibility determination and fielding a questionnaire to eligible AGYW, if written informed consent was granted. Eligible AGYW were emancipated 15-17-year-olds according to the Guidelines for Conducting Adolescent HIV Sexual and Reproductive Health Research in Kenya [33] and young women aged 18-24 years. Once the AGYW was confirmed to be eligible, the enumerator performed consent procedures and administered the questionnaire. The process was halted once 33 participants in the CHU were attained. If they reached the CHU boundary and the quota was not reached, the enumerator and CHP returned to the central point and spun the pen again, repeating this process until the sample was attained.

### Data collection procedures

On arrival at a listed household, the enumerator and CHP introduced themselves and requested to speak to the listed AGYW in a private spot within the residence that ensured auditory and visual privacy. The CHP then left, and the female enumerator sought verbal consent to ask screening questions to confirm eligibility. Where a household had two or more AGYW, one was selected using the paper-picking method: each AGYW chose one of two or three crumpled papers marked either ‘yes’ or ‘no’, and the AGYW who picked ‘yes’ proceeded with the survey. The enumerator administered the questionnaire electronically using REDCap software, in English or Swahili according to the participant’s preference. The survey took approximately 30 minutes. During fieldwork, enumerators used the offline version of REDCap, and data were synced to a secure institutional server immediately after each survey or before the end of the day.

### Study measures

The questionnaire collected data on AGYW’s socio-demographic characteristics, sexual and reproductive health behaviors, and the three outcome measures. Socio-demographic questions covered age, marital status, level of education, parity, and standard questions used to compute wealth index quintiles adapted from Kenya Demographic and Health Surveys. Behavioral questions explored AGYW’s current contraceptive and HIV prevention method use, HIV risk perception, access to PrEP counselling from a health provider, and exposure to the *JipendeJiPrEP* campaign and the AGYW-centered interventions.

Likert-type scales measured PrEP self-efficacy, attitudes, and perceived social approval for PrEP. **PrEP attitudes** were assessed using a 20-item Likert scale with five response options: 1=*strongly agree*, 2=*agree*, 3=*neutral*, 4=*disagree,* and 5=*strongly disagree*. Items were adapted from various studies [34], [35]. A higher score denoted a positive appraisal for PrEP. During analysis, four items were reverse-coded. **PrEP self-efficacy** was measured using a 10-item scale with similar response options as for PrEP attitudes. It was adapted from the scale by Hull et al. [34] and Grimley et al. [36], adapting the scale to assess AGYW’s self-confidence to negotiate, access, adhere to, and disclose PrEP use to sexual partners. Three items exploring the AGYW’s confidence to decline unsafe sex were included following the high incidence of sexually transmitted infections established in this context based on the Evidence for Contraceptive Options and HIV Outcomes trial [37]. Responses to all but one item were reverse coded so that a higher score implied higher self-efficacy. **Perceived social approval for PrEP** was measured using a 10-item scale with five response options similar to PrEP attitudes, adapting some items from the literature [35]. Statements explored the perceived approval of PrEP use by the AGYW’s close friends, relatives, and sexual partners. All but one item were reverse coded during analysis, ensuring that a higher score denoted a high perceived approval.

### Data analysis

Descriptive statistics (means, standard deviations, and frequencies) summarized participants’ socio-demographic and behavioral characteristics. Chi-square or Fisher’s exact tests compared the participant characteristics between AGYW from Homa Bay and Migori counties. For each scale (PrEP attitudes, self-efficacy, and perceived social approval for PrEP), internal consistency was assessed using Cronbach’s alpha (Table 4). Each respondent’s mean item score was then computed by summing the scores for all items in the scale and dividing by the number of items, giving scores from 1 to 5. Kolmogorov-Smirnov and Shapiro-Wilk tests showed that the scores were not normally distributed.

Before model building, we explored correlations between the three study measures and selected literature-informed covariates (age, educational level, marital status, wealth index scores, number of children, ever receiving counselling from a provider, residence, county, and exposure to the *KujiPrEP ni kujipanga poa* slogan [35], [38], [39], [40]. The correlation matrix is shown in Table 8. Pearson’s correlation was used because it performs well even for non-normally distributed data [41]. All covariates were retained for adjustment except number of children and wealth index quintiles, which were not significantly correlated with any of the three study measures. Exposure to the AGYW-centered messaging was defined as a binary variable. Participants were classified as exposed if they answered "yes" to either "*Have you heard of the KujiPrEP ni Kujipanga poa campaign?*" or "*Have you ever seen this slogan?*" (asked with prompted recall using the slogan’s image).

To compare mean scores on the three measures between AGYW from Migori and Homa Bay (objective 1), we fitted unadjusted generalized linear models (GLMs) for each measure with county as the primary covariate. We then fitted multivariable GLMs that added the selected covariates. To identify factors associated with exposure to AGYW-centered messaging (objective 2), we fitted GLMs with a binomial distribution and logistic link. To compare mean scores between exposed and unexposed AGYW (objective 3), we fitted unadjusted GLMs with exposure as the primary covariate, followed by multivariable GLMs using the same covariates as for objective 1. GLMs for mean scores used the Gaussian family with an identity link and robust standard errors clustered by CHU, the primary sampling unit, to account for the correlation of responses among AGYW within the same CHU. Results are presented as unadjusted and adjusted beta coefficients and odds ratios (ORs) with 95% confidence intervals (95% CI). Statistical significance was set at a two-sided p<0.05. Missing data were minimal and were not imputed; each model was restricted to participants with complete data on the variables included in that model. Analyses were conducted using Stata 15.0.

## Results

### Socio-demographic and behavioral characteristics

Overall, 693 AGYW consented and were recruited, with nearly equal numbers from Homa Bay (344) and Migori (349). As depicted in Table 2, three-quarters of participants were drawn from rural communities. Participants’ mean age was 19.8 (SD=2.5), with slightly more girls aged 20-24 in both groups. Across the groups, two in five AGYW had attained at least secondary education. Over half of AGYW were unmarried, though those from Migori were significantly more likely to be married. Further, slightly over half of the AGYW had given birth, and most had one child. More AGYW from both counties originated from households in the lowest wealth index quintiles.

**Table 2.** Participants’ socio-demographics.

| **Variable** | **Category** | **AGYW (N=693)** |  |  |  |
|  |  | **Overall** | **Homa Bay County (n=344)** | **Migori County (n=349)** | ***p* value** |
|---|---|---|---|---|---|
| Residence | Peri-urban | 172 (24.82%) | 87 (25.29%) | 85 (24.35%) | .776 |
|  | Rural | 521 (75.18%) | 257 (74.71%) | 264 (75.64%) |  |
| Age in years | 15-19 | 325 (46.90%) | 163 (47.38%) | 162 (46.42%) | .799 |
|  | 20-24 | 368 (53.10%) | 181 (52.62%) | 187 (53.58%) |  |
| Highest level of education attained | None or informal | 50 (7.22%) | 17 (4.94%) | 33 (9.46%) | .141 |
|  | Primary | 338 (48.77%) | 173 (50.29%) | 165 (47.28%) |  |
|  | Secondary | 263 (37.95%) | 134 (38.95%) | 129 (36.96%) |  |
|  | Tertiary and above | 42 (6.30%) | 20 (5.81%) | 22 (6.30%) |  |
| Marital status | Married/ partnered | 301 (43.54%) | 84 (24.4%) | 217 (62.32%) | **<.001** |
|  | Single/not partnered | 392 (56.56%) | 260 (75.6%) | 132 (37.78%) |  |
|  | None | 316 (45.60%) | 151 (43.90%) | 165 (47.28%) | .325 |
| Number of children | One | 265 (38.24%) | 141 (40.99%) | 124 (35.53%) |  |
|  | Two or more | 112 (16.16%) | 52 (15.12%) | 60 (17.19%) |  |
| Wealth index quintiles | First quintile | 193 (27.89%) | 93 (27.03%) | 100 (28.67%) | .171 |
|  | Second quintile | 193 (27.89%) | 94 (27.33%) | 99 (28.37%) |  |
|  | Third quintile | 127 (18.33%) | 55 (16.0%) | 72 (20.63%) |  |
|  | Fourth quintile | 91 (13.13%) | 49 (14.24%) | 42 (12.03%) |  |
|  | Fifth quintile | 89 (12.84%) | 53 (15.41%) | 36 (10.32%) |  |

### Sexual and reproductive health and experiences with PrEP

All AGYW except 12.7% were sexually active, with 16.1 (SD=2.3) years reported as the mean age at first sexual encounter. Only one-third of sexually active girls had sex the month before the survey. Less than half (47.6%) of sexually active AGYW used an HIV prevention method with their partner during the most recent sexual encounter; almost all used a male condom. One AGYW used a female condom, while only three AGYW were using PrEP during the sexual encounter, all from Migori County. Only one-third of sexually active AGYW reported a perceived risk of HIV acquisition. Less than one in five AGYW had ever received information or counselling from a health provider, while only 30 AGYW had ever used PrEP, 19 from Migori and 11 from Homa Bay. Only seven AGYW were using PrEP during the study. Most AGYW, except 3.1%, had tested for HIV before the survey. Further, less than half (44.4%) of AGYW were using a contraceptive method. The implant (56%), condoms (25.1%), and injectable (19.2%) were the most preferred methods. A quarter of AGYW were exposed to the *JiPende JiPrEP* campaign slogan. Significantly more AGYW from Migori were exposed to the campaign slogan as depicted in Table 3. Importantly, 72.4% of AGYW from Migori who were exposed to *JipendeJiPrEP* were also exposed to *KujiPrEP ni kujipanga Poa* compared to 38.1% of AGYW from Homa Bay.

**Table 3:** AGYW behavioral profile and exposure to PrEP information.

| **Variable\*** | **Category** | **AGYW (N=693)** |  |  |  |
|  |  | **Overall** | **Homa Bay County** | **Migori County** | ***p* value** |
|---|---|---|---|---|---|
| Ever had sex (n=691) | Yes | 605 (87.6%) | 304 (88.4%) | 301 (86.7%) | .517 |
| Mean age at first sex (n=591)<sup>\$</sup> | - | 16.1 (2.3) | 16.2 (2.4) | 16.0 (2.2) | .079 |
| Had sex in the last month (n=605) | Yes | 226 (37.4%) | 90 (29.6%) | 136 (45.2%) | **<.001** |
| Used HIV prevention method during last sexual encounter (n=605) | Yes | 288 (47.6%) | 164 (54.0%) | 124 (41.2%) | **.002** |
| HIV prevention method used (n=288) | Condom | 285 (99.0%) | 164 (100%) | 121 (97.6%) | **.045** |
| Perceived HIV risk (if sexually active) (n=605) | Yes | 219 (36.2%) | 113 (37.2%) | 106 (35.2%) | .617 |
| Ever received PrEP information or counselling from a health provider (n=689) | Yes | 120 (17.4%) | 48 (14.0%) | 72 (20.8%) | **.037** |
| Ever used PrEP (n=690) | Yes | 30 (5.0%) | 11 (3.6%) | 19 (6.3%) | .121 |
| Heard or seen the *JiPende JiPrEP* slogan (n=693) | Yes | 176 (25.4%) | 42 (12.2%) | 134 (38.4%) | **<.001** |
| Heard or seen the *KujiPrEP ni kujipanga Poa* slogan (n=693) | Yes | 219 (31.6%) | 55 (16.0%) | 164 (47.0%) | **<.001** |

**Notes:**
\*denominators vary depending on relevance of variable to different sub-groups
<sup>\$</sup>non-response to this question was 14.5% owing to its sensitivity

### PrEP self-efficacy, attitudes, and perceived influencers’ approval

The mean scores for PrEP self-efficacy, attitudes, and perceived influencers’ approval for PrEP were modest (range 3.03 - 4.04) across the groups. Across the three measures, mean scores were higher for Migori AGYW but the differences were only statistically significant for PrEP attitudes (Table 4).

**Table 4:** Mean scores of PrEP attitudes, self-efficacy and perceived social approval for PrEP.

|  | **Cronbach ά** | **Overall**<br>Mean (SD) | **AGYW group** |  | ***p* value** |
|  |  |  | **Homa Bay County**<br>Mean (SD) | **Migori County**<br>Mean (SD) |  |
|---|---|---|---|---|---|
| PrEP attitudes | 0.832 | 3.51 (0.64) | 3.42 (0.59) | 3.59 (0.67) | **.001** |
| PrEP self-efficacy | 0.691 | 3.99 (0.66) | 3.94 (0.62) | 4.04 (0.70) | .062 |
| Perceived social approval for PrEP | 0.777 | 3.08 (0.78) | 3.03 (0.68) | 3.13 (0.86) | .100 |

In both unadjusted and adjusted GLMs, AGYW from Migori County had higher mean scores than those from Homa Bay for PrEP self-efficacy, attitudes, and perceived social approval, but only the difference in PrEP attitudes was statistically significant (Table 5). Mean attitude scores were 0.169 points higher among Migori AGYW in the unadjusted model (95% CI 0.075–0.264, *p*<.001) and 0.150 points higher after adjusting for age, education level, marital status, receipt of PrEP counselling from a provider, and residence (95% CI 0.039–0.260, *p*=.008). Differences in PrEp self-efficacy and perceived social approval were not significant.

**Table 5:** Association between county of origin and mean scores for PrEP self-efficacy, attitudes and perceived influencers’ approval.

|  | **Unadjusted GLM\*** |  | **Adjusted GLM<sup>\$</sup>** |  |
|  | **β [95% CI]** | ***p* value** | **β [95% CI]** | ***p* value** |
|---|---|---|---|---|
| PrEP self-efficacy scores | 0.094 [-0.004 - 0.193] | .061 | 0.025 [-0.086 - 0.136] | .658 |
| PrEP attitude scores | 0.169 [0.075 - 0.264] | **<.001** | 0.150 [0.039 - 0.260] | **.008** |
| Perceived social approval for PrEP scores | 0.097 [-0.018 - 0.213] | .098 | 0.065 [-0.072 - 0.201] | .352 |

**Notes:**
\*Models fitted using robust standard errors clustered at CHU level
<sup>\$</sup>Models adjusted for age, education level, marital status, ever receiving counselling from a provider, and residence

### Exposure to AGYW-centered messaging

Regarding exposure to and engagement with the AGYW-centered messaging, 31.6% of the AGYW had heard of or seen the *KujiPrEP ni kujipanga poa* campaign slogan (5.9% with prompted recall), including 47% of the AGYW from Migori County compared with 16% from Homa Bay County (*p <.001)*. The main sources of information through which AGYW were exposed to the slogan were posters (17.5%), branded T-shirts (13.0%), and reflector jackets (6.2%). Engagement with the AGYW-centered intervention components was low: 95 (13.7%) received branded merchandise, 34 (4.9%) participated in the PrEP events, and 49 (7.1%) served as peer educators or youth peer providers. Only 5 AGYW had heard of peer-driven conversations. Among AGYW who had engaged with the different sources of information, the most recalled messages were about what PrEP is (30.3%), where to get PrEP (8.9%), PrEP safety and tolerability (7.4%), how PrEP works (3.8%), and who is eligible for PrEP (3.8%).

In the analysis to determine the factors associated with exposure to the *KujiPrEP ni kujipanga poa* campaign, AGYW were significantly more likely to be exposed based on age, county of origin, ever receiving PrEP counselling from a health provider, and exposure to the *Jipende JiPrEP* campaign, as depicted in Table 6. AGYW from Migori were nearly four times more likely to be exposed; those who had received counselling from a provider were three times more likely to have been exposed, and those who had been exposed to the National *JipendeJiPrEP* campaign were over four times more likely to be exposed.

**Table 6:**
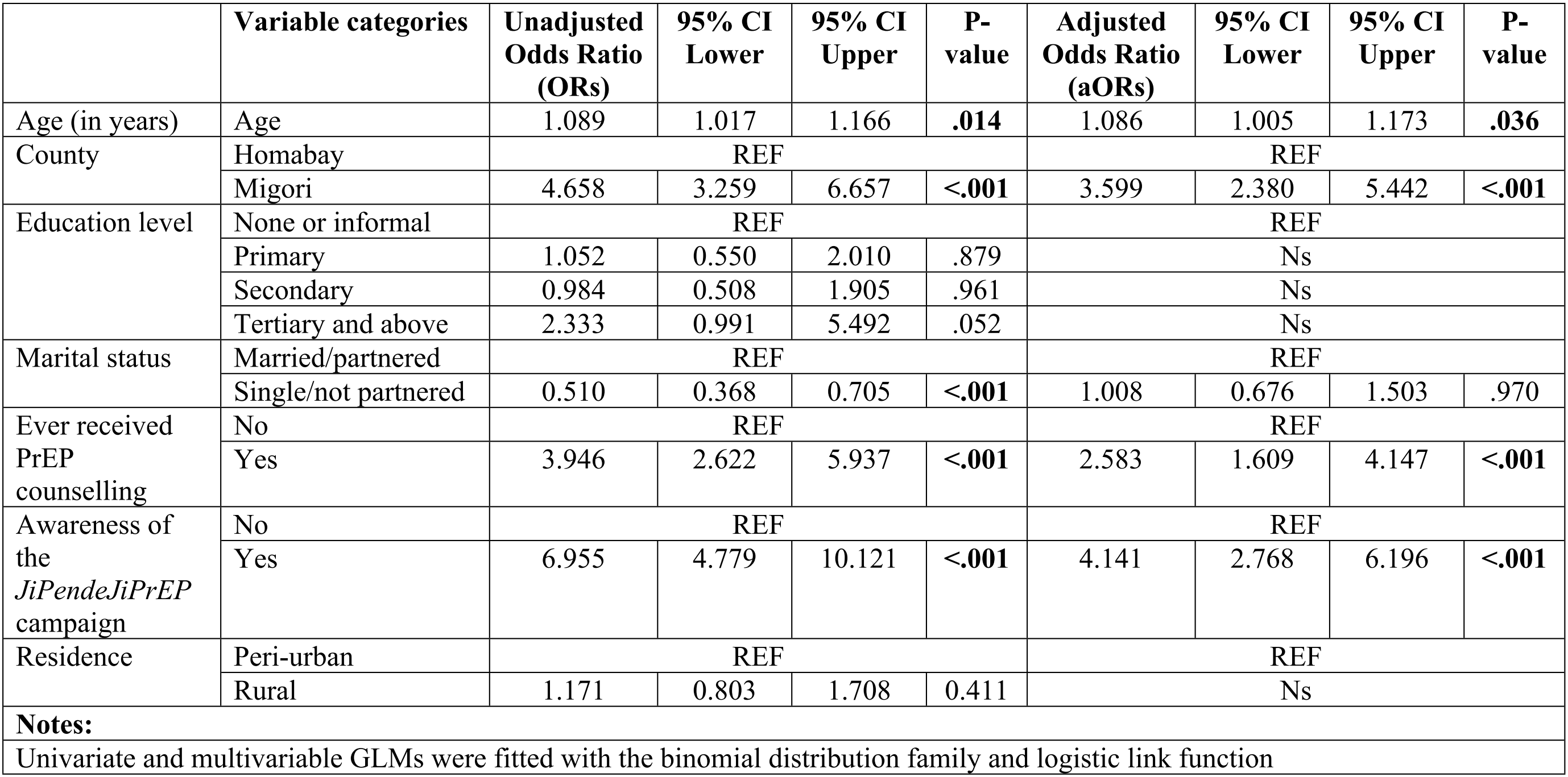
Factors associated with exposure to the *KujiPrEP ni kujipanga poa* campaign.

|  | **Variable categories** | **Unadjusted Odds Ratio (ORs)** | **95% CI Lower** | **95% CI Upper** | **P-value** | **Adjusted Odds Ratio (aORs)** | **95% CI Lower** | **95% CI Upper** | **P-value** |
|---|---|---|---|---|---|---|---|---|---|
| Age (in years) | Age | 1.089 | 1.017 | 1.166 | **.014** | 1.086 | 1.005 | 1.173 | **.036** |
| County | Homabay | REF |  |  |  | REF |  |  |  |
|  | Migori | 4.658 | 3.259 | 6.657 | **<.001** | 3.599 | 2.380 | 5.442 | **<.001** |
| Education level | None or informal | REF |  |  |  | REF |  |  |  |
|  | Primary | 1.052 | 0.550 | 2.010 | .879 | Ns |  |  |  |
|  | Secondary | 0.984 | 0.508 | 1.905 | .961 | Ns |  |  |  |
|  | Tertiary and above | 2.333 | 0.991 | 5.492 | .052 | Ns |  |  |  |
| Marital status | Married/partnered | REF |  |  |  | REF |  |  |  |
|  | Single/not partnered | 0.510 | 0.368 | 0.705 | **<.001** | 1.008 | 0.676 | 1.503 | .970 |
| Ever received PrEP counselling | No | REF |  |  |  | REF |  |  |  |
|  | Yes | 3.946 | 2.622 | 5.937 | **<.001** | 2.583 | 1.609 | 4.147 | **<.001** |
| Awareness of the *JiPendeJiPrEP* campaign | No | REF |  |  |  | REF |  |  |  |
|  | Yes | 6.955 | 4.779 | 10.121 | **<.001** | 4.141 | 2.768 | 6.196 | **<.001** |
| Residence | Peri-urban | REF |  |  |  | REF |  |  |  |
|  | Rural | 1.171 | 0.803 | 1.708 | 0.411 | Ns |  |  |  |

**Notes:**
Univariate and multivariable GLMs were fitted with the binomial distribution family and logistic link function

### Exposure to AGYW-centered messaging and PrEP self-efficacy, attitudes and perceived social approval

In analyses examining the association between exposure to AGYW-centered messaging and PrEP self-efficacy, attitudes, and perceived social approval, mean scores were consistently higher among exposed AGYW than among those unexposed. Exposed AGYW reported significantly greater PrEP self-efficacy compared with their unexposed counterparts (mean = 4.18, SD = 0.65 vs. mean = 3.90, SD = 0.65; *p < .001*). Similarly, exposed AGYW demonstrated significantly more favorable attitudes toward PrEP (mean = 3.62, SD = 0.68 vs. mean = 3.45, SD = 0.61; *p = .001*) and higher perceived influencer approval of PrEP use (mean = 3.17, SD = 0.71 vs. mean = 3.03, SD = 0.90; *p = .033*). In the unadjusted models, exposure to AGYW-centered messaging was associated with a 0.278-point increase in PrEP self-efficacy scores and a 0.166-point increase in PrEP attitude scores relative to non-exposure. These associations remained statistically significant after adjustment for potential confounders, as shown in Table 7. Although exposed AGYW also reported higher perceived social approval scores, the association was not statistically significant in either the unadjusted or adjusted models.

**Table 7:** Association between exposure status to the AGYW-centered messaging and PrEP self-efficacy, attitudes and social approval mean scores.

|  | **Unadjusted GLM\*** |  | **Adjusted GLM<sup>\$</sup>** |  |
|  | **B coefficient [95% CI]** | ***p* value** | **β coefficient [95% CI]** | ***p* value** |
|---|---|---|---|---|
| PrEP self-efficacy | 0.278 [0.174 - 0.383] | **.002** | 0.186 [0.061 – 0.310] | **0.004** |
| PrEP attitudes | 0.166 [0.061 - 0.272] | **<.001** | 0.137 [0.015 - 0.259] | **0.027** |
| Perceived social approval for PrEP | 0.134 [-0.001 - 0.270] | .051 | 0.021 [-0.134 - 0.176] | 0.792 |

**Notes:**
\*Models fitted using robust standard errors
<sup>\$</sup>Models adjusted for age, education level, marital status, ever receiving counselling from a provider, and residence

## Discussion

Our study, conducted three years after PrEP introduction in Kenya, demonstrated low PrEP uptake among AGYW in two of the five counties with the highest HIV incidence, which were prioritized for PrEP scale-up [42]. Despite the suboptimal PrEP uptake, scores for PrEP self-efficacy, attitudes, and perceived social approval were above average, suggesting that AGYW in these communities viewed PrEP favorably. This reception of PrEP signals an opportunity for programs to revamp and invest in comprehensive campaigns that deliberately market PrEP and may indicate openness to newer and emerging HIV prevention tools. The score patterns for PrEP self-efficacy, attitudes, and perceived social approval are consistent with evidence exploring psychosocial determinants for PrEP uptake elsewhere [34]. The evidence on the value of improving PrEP self-efficacy, attitudes, and social approval in the process of enhancing PrEP uptake and persistence has solidified in the last half-decade [43]. Emerging evidence suggests that self-efficacy and social acceptability may increase when trust-building interventions are combined with improved service delivery, PrEP normalization, action on social barriers, and stronger social connectedness among potential users [44]. Our findings affirm the need to keep refining tailored strategies for creating awareness of, and demand for, oral PrEP.

We sought to establish whether AGYW-centered messaging produces population-level changes in PrEP self-efficacy, attitudes, and influencers’ approval. Residing in communities where the messaging was implemented was associated with higher PrEP attitude scores, but not with self-efficacy or social approval. This may reflect the messaging’s two-pronged design, conceptualized through the HCD process. The first prong comprised targeted engagement activities to generate PrEP demand among AGYW by increasing PrEP knowledge, building a strong value proposition (that PrEP enables AGYW to pursue their life aspirations without fear of HIV), addressing concerns, and providing a streamlined referral mechanism. The second prong targeted the wider community, positioning PrEP as valuable for all without referring to a specific group. These findings concur with emerging research showing that demand creation messages should position PrEP as increasing users’ agency and helping them pursue life goals without fear of HIV, rather than treating HIV risk as a prerequisite for use[43]. The lack of association with self-efficacy may reflect limited engagement in brighter future events and peer-driven conversations, the two components through which AGYW would be persuaded to initiate PrEP through detailed discussions and testimonials from peers with lived experience. These components would likely have improved self-efficacy through three of the four mechanisms described by social cognitive theory: verbal persuasion, observing others successfully model the behavior, and emotional arousal, such as addressing anxieties about side effects [45]. Moreover, a single contact with the events may have been insufficient, because mastery requires graded exposure to opportunities to practice the behavior. The lack of association with social approval may be because shifting descriptive norms, enhancing acceptability, building stakeholder support, and reducing opposition require more intensive and prolonged engagement, and because PrEP was still nascent in these communities [43], [46]. Notably, emerging evidence alludes to the fact that social support for interventions - perceived or enacted - is a complex phenomenon influenced by an individual’s identity, power dynamics between receivers and givers, the relational circumstances, and the community-wide discourse about the issue at hand [47]. Our findings imply that additional optimization of the intervention components is needed to increase the intervention’s effectiveness in this area.

Our study documented modest exposure and suboptimal engagement with the specific components of the AGYW-centered interventions, although reasonably higher levels were observed in Migori. Plausible explanations include the short implementation period (the evaluation occurred less than a year after implementation began), targeted mobilization that missed specific AGYW segments, misalignment between how components were described during implementation and the terms used in the evaluation, and failure to saturate message reach among AGYW in the selected CHUs. AGYW from Migori were more likely to be exposed, consistent with where the interventions were implemented. The higher exposure among AGYW who had received PrEP counselling from a provider and among those exposed to JipendeJiPrEP, is notable and matches the expected mechanisms of both interventions. AGYW engaging with the AGYW-centered components were expected to join an individualized provider session for PrEP eligibility screening and to initiate PrEP immediately or later. Similarly, IEC materials branded JipendeJiPrEP were likely disseminated and prominently displayed at these events. The two campaigns may therefore have worked synergistically to increase exposure to each other. Our findings reinforce calls to integrate multiple awareness and demand creation messages for PrEP, blending population-specific messaging with universal awareness messaging, to normalize PrEP and create sustainable demand [48].

Finally, exposure to AGYW-centered messaging was associated with higher PrEP self-efficacy and attitude scores, but not with social approval. These findings are promising and suggest the potential for the AGYW-centered intervention components to build AGYW competencies and confidence towards accessing and using PrEP but also to shift their perspectives positively. Our study did not tease out associations between exposure to each of the specific intervention components and the three study measures because the components were executed in parallel and participation in any element(s) did not prevent or guarantee participation in another. There is a window of opportunity for implementation research to determine the minimum intervention dosage that AGYW would need exposure to so as to show positive outcomes. This could also demonstrate which components are least effective so that they are dropped or are optimized to increase intervention effectiveness. Regarding the lack of association between exposure and social approval for PrEP, we posit that PrEP was still a new intervention at the time of the study, and more investments were required to increase its acceptability and normalize its use across all populations within communities where AGYW reside. AGYW rely on immediate key influencers and intermediate contextual factors for decision-making than other population groups [34] as was affirmed by a South African AGYW study [49]. Consequently, a demand creation approach that blends targeted messaging for specific groups with general messaging is essential to surmount the ridicule, discrimination or stigma that AGYW might anticipate from initiating PrEP [14].

Our findings should be interpreted cautiously. First, the comparative cross-sectional design lacked baseline values, so it can only suggest potential for impact and has internal validity constraints [50]. Uninvestigated factors may also have contributed to the associations observed. Second, we presumed some saturation among AGYW in Migori, which would allow population-level impact to be documented. However, as argued earlier, targeted mobilization may have left key AGYW segments unreached, yet household-based recruitment included them. In retrospect, exit surveys with AGYW receiving services at health facilities might have better captured those likely to have encountered the interventions. Third, Homa Bay was an imperfect comparison group. HIV care and AGYW-targeted programs such as DREAMS had begun incorporating PrEP messages into routine health education talks in facilities nationwide [23]. We suspect that providers and community mobilisers from Homa Bay may have been especially enthusiastic to disseminate PrEP messages given the county’s status as Kenya’s highest-burden county. Furthermore, the *JipendejiPrEP* campaign might have sufficiently influenced shifts to PrEP self-efficacy, attitudes, and social approval, leaving little room for the AGYW-centered messages to yield meaningful incremental change [22]. Fourth, although we rigorously trained enumerators, social desirability bias in self-reported data was probably not fully eliminated. Despite these limitations, our study expands the evidence on the potential of AGYW-centered demand creation interventions for HIV prevention.

## Conclusions

Our study demonstrated promising results about how AGYW-centered messaging could positively influence AGYW to report higher PrEP self-efficacy and positive attitudes towards PrEP, provided they are exposed to and adequately engaged with the various aspects of the interventions. This reinforces growing calls to co-create demand creation interventions with AGYW and to tailor them to diverse socio-cultural contexts. Message delivery and targeted mobilization should be optimized to increase engagement with intervention components and achieve population-level saturation without omitting sub-groups. The community awareness and engagement components also warrant strengthening to enhance universal approval of PrEP, which is vital for an enabling environment in which AGYW can initiate and sustain use. Perceived and actual support from key influencers for AGYW’s PrEP decisions needs rigorous investigation. Our study provides a foundation for methodologically robust evaluations of PrEP-promoting interventions across diverse populations.

## Authors’ contributions

AM and DW conceptualized the study and supported field implementation. AM and AT conducted data analysis. AM, DW, RB, AT, SO and JS supported the drafting of the manuscript and the interpretation of the findings. All authors reviewed the manuscript and authorized its submission.

## Acknowledgements

We would like to acknowledge the relentless support we received from Kenya’s Ministry of Health, the County Governments of Homa Bay and Migori, and Jhpiego and Population Services Kenya, the Jilinde Project consortium partners involved with this component. We sincerely appreciate the financial support received from the Gates Foundation.

## Data Availability Statement

Data used for this article are publicly available and can be obtained through this link: 10.6084/m9.figshare.35462890.

## Supporting Information file 1: Correlation matrix between key variables selected for analysis

**Table 8:** Correlation matrix for literature-informed covariates and the three study measures.

|  | **1** | **2** | **3** | **4** | **5** | **6** | **7** | **8** | **9** | **10** | **11** |
|---|---|---|---|---|---|---|---|---|---|---|---|
| 1. Mean PrEP attitude score | 1 |  |  |  |  |  |  |  |  |  |  |
| 2. PrEP self-efficacy score | .507<sup>**</sup> | 1 |  |  |  |  |  |  |  |  |  |
| 3. Perceived approval for PrEP score | .553<sup>**</sup> | .437<sup>**</sup> | 1 |  |  |  |  |  |  |  |  |
| 4. Age (years) | 0.054 | .095<sup>*</sup> | .077<sup>*</sup> | 1 |  |  |  |  |  |  |  |
| 5. County of residence | .132<sup>**</sup> | 0.072 | 0.061 | 0.000 | 1 |  |  |  |  |  |  |
| 6. Education level | .080<sup>*</sup> | .129<sup>**</sup> | .137<sup>**</sup> | .419<sup>**</sup> | -0.037 | 1 |  |  |  |  |  |
| 7. Marital status | -.082<sup>*</sup> | -.086<sup>*</sup> | -0.061 | -.219<sup>**</sup> | -.382<sup>**</sup> | .137<sup>**</sup> | 1 |  |  |  |  |
| 8. Wealth index scores | -0.008 | 0.062 | -0.012 | .094<sup>*</sup> | -0.059 | .256<sup>**</sup> | 0.071 | 1 |  |  |  |
| 9. Number of children | 0.040 | 0.012 | 0.036 | .379<sup>**</sup> | -0.010 | -.166<sup>**</sup> | -.380<sup>**</sup> | -.150<sup>**</sup> | 1 |  |  |
| 10. Received PrEP counselling from a health provider | .137<sup>**</sup> | .237<sup>**</sup> | .232<sup>**</sup> | .097<sup>*</sup> | .089<sup>*</sup> | .081<sup>*</sup> | -0.073 | -0.021 | 0.027 | 1 |  |
| 11. Exposed to the *KujiPrEP ni kujipanga poa* campaign | .122<sup>**</sup> | .195<sup>**</sup> | .081<sup>*</sup> | .097<sup>*</sup> | .332<sup>**</sup> | 0.048 | -.154<sup>**</sup> | 0.007 | 0.058 | .262<sup>**</sup> | 1 |

## List of abbreviations

AGYW: Adolescent girls and young women
CHU: Community health unit
CHV: Community health volunteer
CI: Confidence interval
GLM: Generalized Linear Model
HCD: Human-centered design
IEC: Information and educational materials
PrEP: Pre-exposure prophylaxis
SSA: Sub-Saharan Africa

